# Longitudinal Training of Community Health Representatives to Perform Artificial Intelligence-Assisted Screening Echocardiography on Rural American Indian Tribal Lands

**DOI:** 10.64898/2026.12.01.26369449

**Authors:** Alan Riley, Rose Thoroughman, David Adams, Andrea Beaton, Kristen Danforth, Sarah Garfield, Sarah Masyuko, McCall Miller, Rose McCreery, Mrinal Yadava, Sarah de Loizaga

## Abstract

**Background:** American Indians in rural areas face barriers to care for cardiovascular disease (CVD), which is a leading cause of death in these communities. We present successful training of community health representatives (CHR) to perform screening echocardiography with artificial intelligence assistance (POCSE-AI) as part of broader public health initiatives against structural heart disease in a rural Eastern Arizona tribe.

**Methods:** A 14-image echocardiography protocol was designed based on prior CVD screening programs, and a competency-based screening echocardiography curriculum was developed. Competencies included psychomotor skills, emergency findings recognition, patient interactions, digital image workflow, and basic counseling. With assessments throughout the curriculum to ensure appropriate progression, content included asynchronous didactics, two-day workshop, proctored deliberate practice scanning at community events, expert- and AI-mediated image quality assessments, and final objective structured clinical examination.

**Results:** Ten CHRs (female: 80%, median age of 52 years) began the training program and none had prior ultrasound experience. All CHRs completed the online modules and participated in workshop. There was variable participation in post-workshop sessions (range: 2 to 29 proctored scans per CHR). Seven CHRs submitted independently obtained studies for assessment, and two CHRs passed AI-mediated image quality assessment metrics. These two CHRs passed the clinical skills exam and subsequently completed 407 POCSE-AI studies over 12 months; 89 (22%) had an abnormal screening based on the POCSE-AI findings triggering additional referral.

**Conclusions:** Competency-based curriculum facilitated task-shifting and enabled CHRs to develop a screening echocardiography program in a remote American Indian community. Future work includes improving participation and certification rates, but our experience supports the importance of well-designed, longitudinal curriculum with targeted assessments to track readiness before independent scanning.

## INTRODUCTION

Cardiovascular disease (CVD) is a leading cause of death for American Indians who also develop CVD at an earlier age, with over a third of CVD deaths occurring before the age of 65.^1^ The disparities in cardiac disease for American Indians are furthered by barriers to early diagnosis and access to specialty cardiac care, particularly in rural areas.^1^ Limited regional availability of specialty cardiac services, compounded by unreliable transportation, often delays or prevents the diagnosis and treatment of CVD on American Indian lands, further exacerbating the burden in these communities.^1–4^ Compared to the well-studied prevalence and risk factors of coronary heart disease among American Indians through the Strong Heart Study,^5^ there is limited information available on the prevalence and impact of structural heart disease (SHD) for these populations. A recent screening echocardiography program in an Eastern Arizona rural community revealed 14% of participants had abnormal findings, with 6% newly diagnosed with SHD.^6^

The advancement of artificial intelligence (AI) in medical imaging has led to democratization of cardiac ultrasound into physician-poor, hard to reach areas.^7–9^ Innovations such as live image acquisition guidance and post-acquisition image segmentation, automated measurements, and production of structured preliminary diagnostic report summaries has empowered task-shifted, novice ultrasound users able to obtain basic echocardiographic assessments.^10–16^ However, availability of portable ultrasound machines with AI does not alone create high quality cardiovascular imaging and diagnostics, particularly in reference to the establishment of long-term programs.

Current commercially available image acquisition guidance systems are not comprehensive enough to assist a novice user in obtaining SHD assessments beyond systolic function or ventricular hypertrophy.^11^ Therefore, novice ultrasound users require more expansive ultrasound and cardiac physiology training beyond the 3 or 4 cardiac B-mode views, including color and spectral Doppler imaging. There are many published examples of intensive educational curricula to teach nonphysician providers the basic psychomotor and interpretation skills for cardiac ultrasound, ^7–9,17^ but longitudinal and competency-based programs are less common.^18–20^ Programs with short, intensive education strategies have demonstrated a post-workshop transitional period where image quality improves progressively with additional experience and a significantly better demonstrable skillset after at least 10-20 scans.^9,21^ Intensive workshops focused on image acquisition also do not allow time to include sonography professional skills education such as patient interactions, digital image storage systems interface, and ongoing quality assurance,^22,23^ which are key components of a sustainable, high-quality cardiovascular imaging program. The identification of key competencies, overcoming logistical challenges, and utilization of modern educational technology to deploy successful, competency-based ultrasound curricula in remote places for task-shifted novice sonographers is under-investigated.

In this paper, we present the successful innovation and deployment of a competency-based, longitudinal curriculum with an explicit pathway for sustainable, semi-autonomous echocardiographic community screening by CHRs as part of their contributions to a broader public health initiative against heart disease within an Eastern Arizona, American Indian tribe.

## METHODS

### Study Setting

The curriculum was designed for implementation within a tribal community living in the east central region of Arizona. Approximately 15,000 Tribal members live on Tribal lands, which spans a geographic area akin to the size of Delaware.^24^ Within Tribal lands, there is an Indian Health Service Unit which provides medical care but does not offer specialized cardiac services. Apart from the Indian Health Service, the Community Health Representative (CHR) program is a federally funded, locally Tribal-contracted program designed to serve as a link between community members and healthcare systems in a culturally informed manner. CHRs provide a range of services including direct patient care, service coordination, patient navigation, and advocacy.^25^

### Screening Echocardiography

Handheld echocardiography devices (Echonous Kosmos) with connection to smart tablets devices were used to obtain images. Hardware was compatible with post-acquisition echocardiographic image processing software (Us2.ai) for preliminary image interpretation and preliminary report generation.^26^ Based on scope of the point-of-care devices used and prior SHD echocardiography screening programs on this Tribal land,^27^ a 14-view protocol was created specific for the project (Supplement 1). Certified CHRs could perform point-of-care screening echocardiography with AI-assisted interpretation (POCSE-AI) at community locations or within their office, with images and reports uploaded to a cloud-based server available for remote interpretation. Cardiologists were available for remote assistance, study overreads and for quality assurance efforts.

### Curriculum

The competency-based screening echocardiography curriculum was innovated based upon well-established educational constructs^28–31^ and was designed to be reproducible in remote locations. The tasks and competencies required for screening echocardiography encounters were identified, including image acquisition, digital image workflow management, report interpretation, professional skills, and basic counseling. The competencies and educational methods were placed in strategically sequenced curricular subunits (Figure 1) to ensure educational efforts were successful and that CHRs were incrementally developing more complex skills.^28,32^ Prior to certification, CHRs scanned patients only with an expert sonographer proctor.

**Figure 1.**
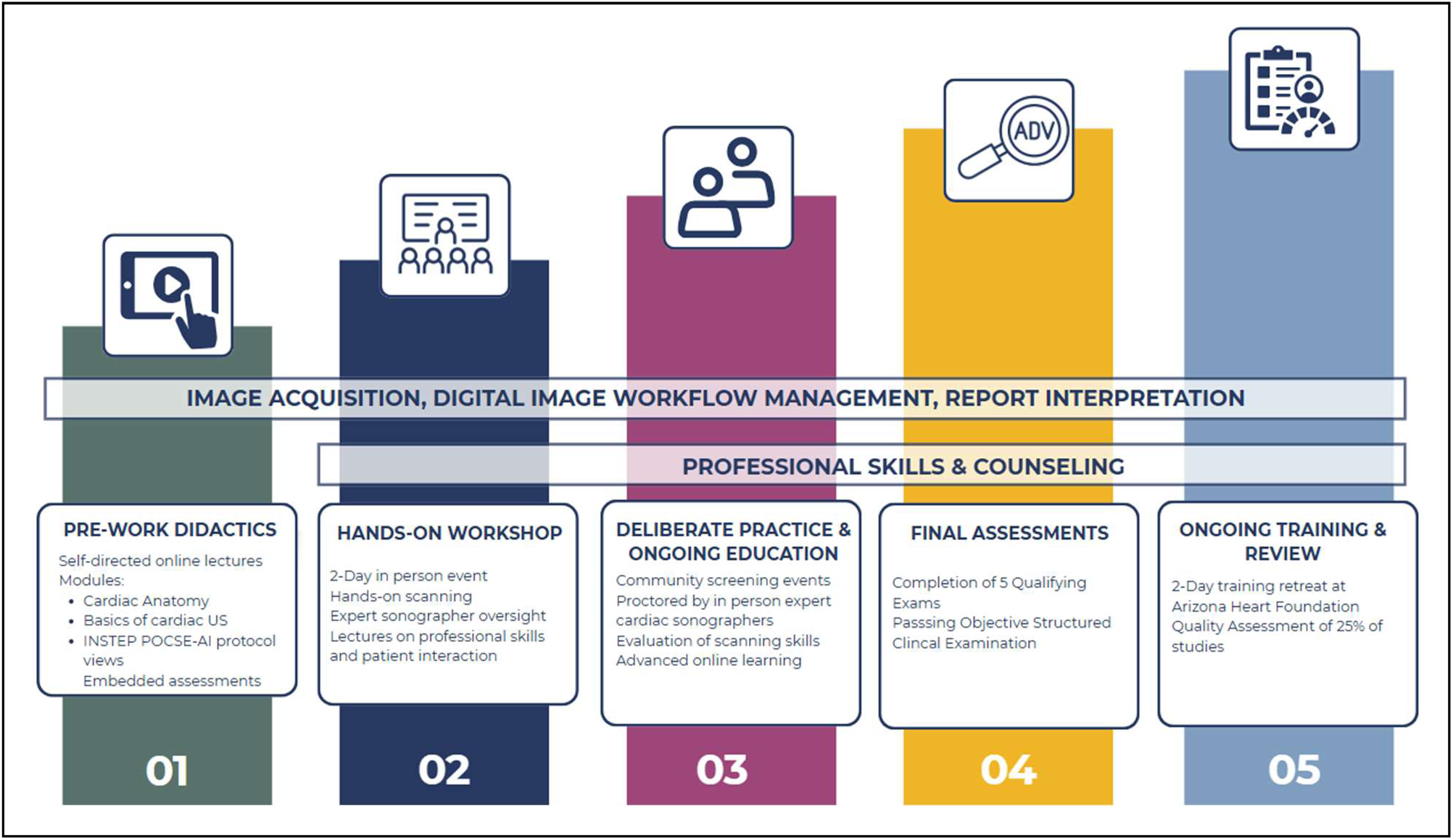
Competency-based Screening Echocardiography Curriculum. The tasks and competencies required for screening echocardiography encounters - image acquisition, digital image workflow management, report interpretation, professional skills, and counseling-placed in strategically sequenced curricular subunits with targeted knowledge checks and assessments.

#### Subunit 1: Pre-Work Didactics

Curriculum began with self-directed online lectures with modules on cardiac anatomy, basics of cardiac ultrasound, and the INSTEP POCSE-AI protocol views; assessments were comprised of embedded multiple-choice quizzes and interactive “check your understanding.” Using reverse-classroom design, lectures were made available to participants 2 months prior to the planned in-person event.

#### Subunit 2: Hands-on Workshop

A two-day in person event was comprised of intensive, hands-on scanning on healthy volunteers with oversight from expert sonographers (3 cardiologists and 5 sonographers) and in-person lectures on professional sonographer skills and patient interactions. Learners rotated through several “stations” in groups of 2-3, practicing scanning with one healthy volunteer patient and two instructors per station. To assess their learning progression over the workshop, the learners were evaluated on an entrustability scale based on how much assistance was required to complete the task, i.e., independently obtained, required verbal assistance, or required manual assistance to obtain each view. At the end of the workshop, each participant attempted the full 14-image protocol and submitted their images for AI-image interpretation.

#### Subunit 3: Deliberate Practice and Post-workshop Education

Following the workshop, deliberate practice^31^ sessions were arranged on Tribal land during which CHRs would scan patients at community cardiovascular screening events proctored by in-person expert cardiac sonographers. These sessions were planned to occur monthly until CHRs were able to achieve independence. During proctored scans, CHRs’ ability to obtain each view was again evaluated by in-person by cardiac experts (sonographer or cardiologist) on the aforementioned entrustability scale.

During the post-workshop period, CHRs also completed advanced topic online learning modules and quizzes on: 1) ergonomics to reduce musculoskeletal injuries, and 2) potential, rare, critical life-threatening INSTEP POCSE-AI findings, i.e., large pericardial effusion and large left-sided intracardiac mass.

#### Subunit 4: Professionalism Workshop

A professionalism and advanced skills workshop was provided via a 2-day training retreat held at a local cardiac sonography school (Arizona Heart Foundation). Select CHRs participated in: 1) one-on-one scanning sessions with senior cardiac sonography students and instructors, 2) didactics on cardiac ultrasound and professionalism, and 3) interactive case-based learning with scripted encounters simulating counseling sessions on POCSE-AI results. Counseling education focused on limitations of screening echocardiography and importance of comprehensive cardiology evaluation.

#### Final Assessments

Final graduation assessments included submission of five qualifying exams and successful completion of Objective Structured Clinical Examination with a volunteer patient. Qualifying exams were defined as a study in which all POCSE views were obtained without proctor verbal or manual assistance, and image quality was confirmed by AI-mediated segmentation and interpretation of all core echocardiographic parameters (left ventricular systolic function, left ventricular size, and left ventricular wall thickness) and at least 3 of 4 secondary echocardiographic parameters (left ventricular diastolic function, right ventricular systolic function, left atrial size, and peak aortic valve velocity). The simulated patient encounter was an end-to-end assessment of a CHR sonography encounter including patient interactions, data entry, digital workflow navigation, and triage of AI-generated preliminary reports. (Supplement 2)

#### Program Evaluation

At the completion of the pre-work didactics and hands-on workshop, CHRs completed post-subunit surveys composed of 5-point Likert scale (1-strongly disagree; 5 - strongly agree) and short answer questions to provide feedback on the learning activities and approaches used. The research team also collected field notes to capture CHR experiences of the program.

## RESULTS

### Demographics

Ten CHRs participated in the training program. Participants were predominantly female (80%) with a median age of 52 years (IQR 50-60), and average of 8 years (IQR 4-16) experience working as a CHR. None of the learners had prior training in diagnostic ultrasound. Educational attainment varied among the 10 participants with three not having completed a high school degree and 1 having obtained an associate degree.

### Image Acquisition Education

All 10 learners completed the first sub-unit of self-directed online didactics. The median time for completing each learning module was 53 minutes (IQR 26-70 minutes). Median module quiz scores were 100% (IQR 96-100).

All learners participated in the two-day training workshop (8 with full attendance, and 2 with partial attendance). The median number of learners’ views evaluated by experts during the workshop was 28 (IQR: 27-30), but there was a wide range of ability demonstrated. Three learners obtained majority of their views independently, while most learners required either verbal assistance or both verbal and manual assistance (Figure 2, A). At the end of the workshop, four CHRs independently obtained the full POCSE-AI protocol per the bedside expert assessment. However, none of the CHR studies (0/4) had image quality sufficient to be analyzed by post-acquisition AI software and meet criteria for a qualifying examination. (Figure 2, B).

**Figure 2.**
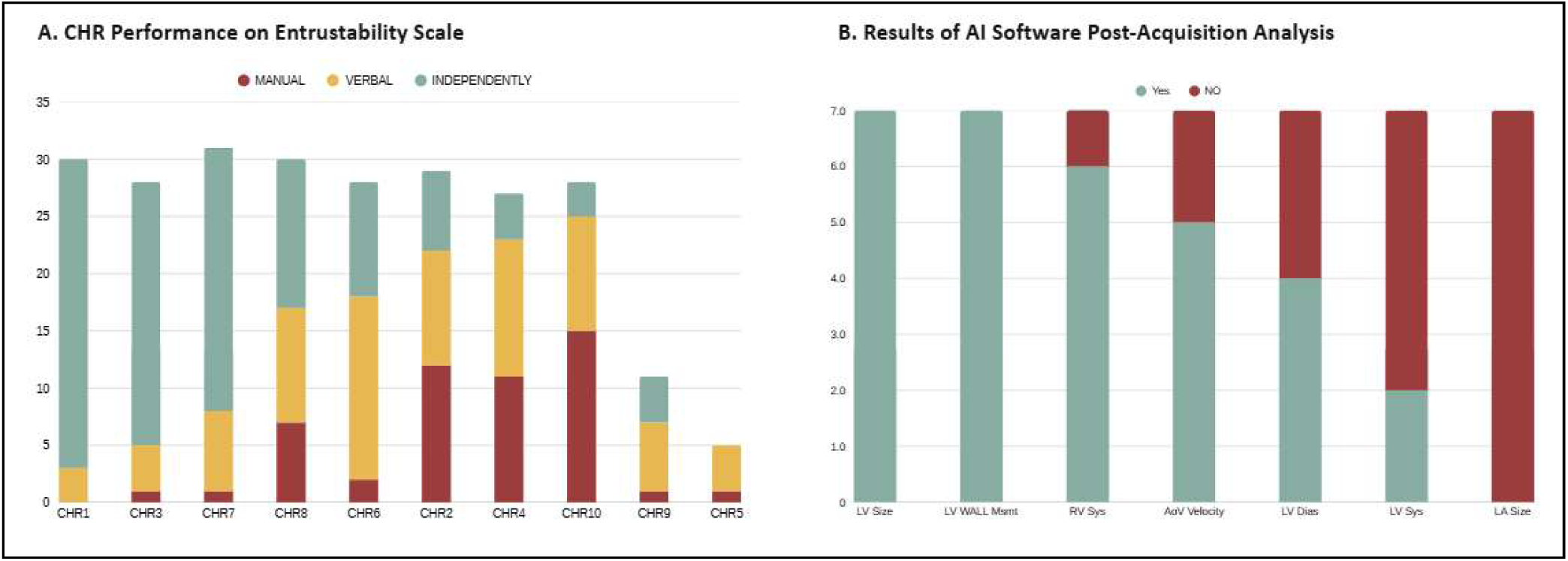
Community Health Representative Performance During Hand-On Workshop. CHR performance during the 2-day hands-on workshop based on evaluation using an entrustability scale based on how much assistance was required to obtain each view, i.e., independently obtained, required verbal assistance, or required manual assistance to obtain each view (A). As an objective marker of image quality, capability of AI software to analyze core echocardiographic parameters from submitted complete protocols at end workshop. (B)

A total of 16 deliberate practice sessions were held in six months after the initial workshop (September 2024 – January 2025) with expert sonographers proctoring learners while they completed scans in the community. All 10 learners started with the practice sessions, but participation waned as some CHRs pivoted to other roles within the program. During the span of this phase of the curriculum, learners obtained varying numbers of proctored POCSE-studies (range: 3 to 29 per learner, median 9).

Five learners submitted qualifying exams, with two of these attaining the required 5 qualifying exams to be eligible to participate in the simulated skills exam. Both passed the Objective Structured Clinical Examination with rates over 90%, one 5 months after the hands-on workshop (January 2025) and one 6 months after the workshop (February 2025). Of the three learners who partially completed requirements, two learners transitioned away from echocardiography screening to other roles within the program. The third learner continues to work toward the goal of completing the skills exam and remains in the role as a supporting, non-independent scanner. (Figure 3).

**Figure 3.**
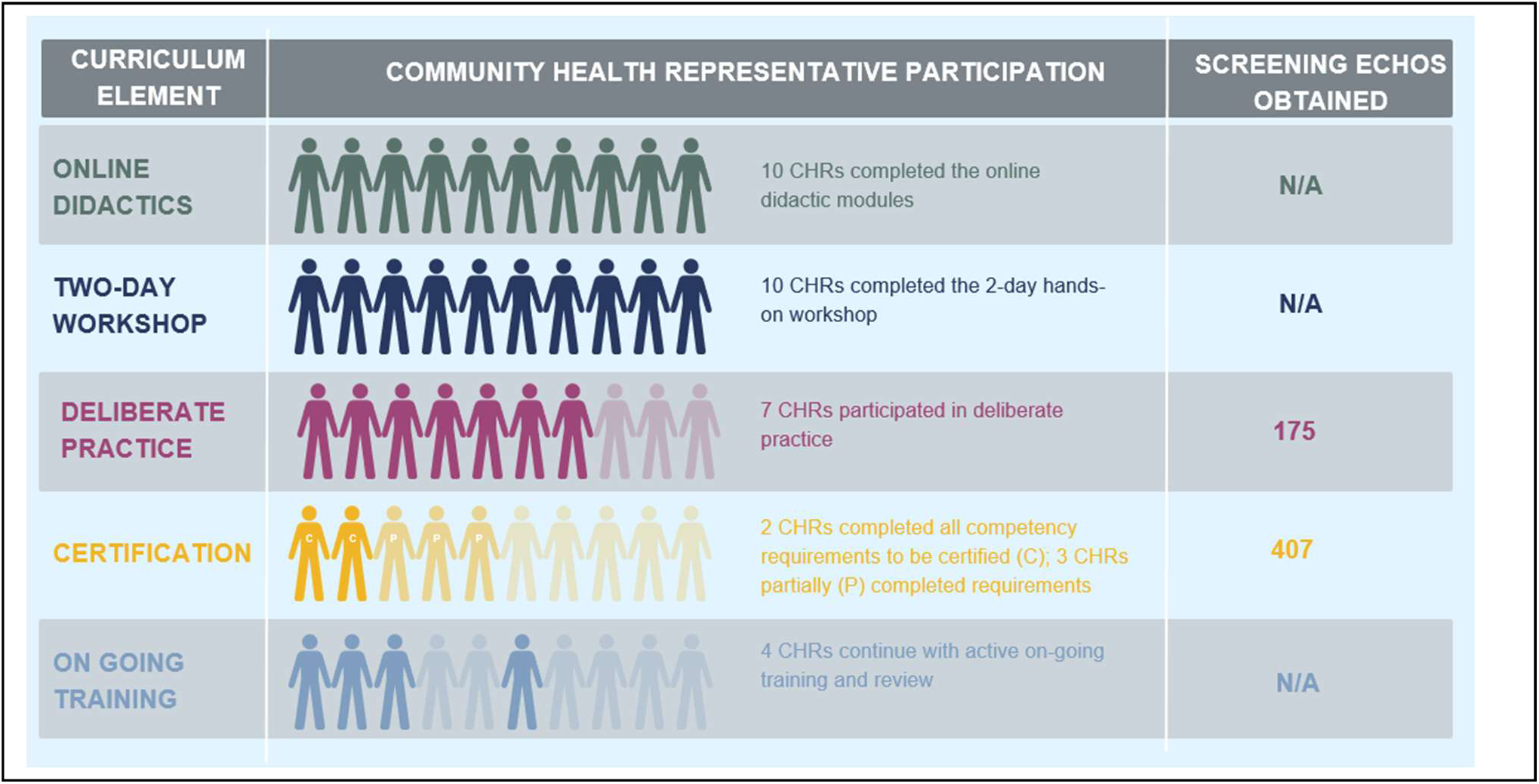
Learner Progression Through the Competency-based Screening Echocardiography Curriculum. Overview of community health representative completion of the competency-based screening echocardiography curriculum.

Three learners (2 certified CHRs and 1 in-training CHR) completed the highest number of scans during deliberate practice (n=19,29,29), and then participated in the 2-day training retreat held at the local sonography school (April 2025). CHRs completed 3 synchronous didactic lectures and 4 advanced scanning sessions. CHRs participated in 4 scripted role-playing activities simulating patient counseling for 4 possible scenarios with immediate in-person feedback from physicians (screening echocardiograms with positive, negative, borderline, and indeterminate results).

Additionally, a fourth CHR with fewer than 10 scans during initial deliberate practice phase reengaged with proctored scanning education > 1 year later (March 2026) with goal to complete necessary certification tasks (Figure 3).

### CHR Feedback on Curriculum

Feedback on the online didactics and hands-on workshop were generally positive. For the didactics, CHRs felt that the lessons were effective at teaching basics of cardiac ultrasound (median 4/5, IQR 0.8), were easy to use (median 3.5/5, IQR 0.7), and helped them feel more confident for the hands-on workshops (median 4/5, IQR 0).

For the majority of learners, the online didactic format of learning was new to them with a preference for hands-on learning rather than online tutorials. Several noted their limited computer skills as an impediment and wished there had been a tutorial on how to navigate the online learning platform. Access to reliable internet across the learners’ Tribal lands, as well as competing work and family responsibilities affected how quickly CHRs were able to complete modules. Regarding didactic content, learners commented on how they appreciated the accompanying figures and images in the lectures. One learner expressed how much they enjoyed the didactics and how it felt like they were back in school again.

For the hands-on workshop, learners reported that the workshop was helpful to learn image acquisition skills (median 5/5, IQR 1) and that there were adequate volunteers upon which to practice the screening protocol (median 4/5, IQR 1). However, learners generally felt that there was not enough time to practice the screening protocol (median 2/5, IQR 2). Following the workshop, the learners highlighted the benefit of hands-on practice on the volunteers, as well as the instruction and feedback from the expert sonographers, but that they wished for a longer training period with more individualized guidance or instruction.

### Screening Echocardiography in the community

Two certified CHRs completed 407 POCSE-AI studies at 4 community locations over 12 months following their completion of the curriculum. Mean patient age was 45 years [IQR: 35 - 59], 60% female. Of patients screened, 89 (22%) had an abnormal screening based on the POCSE-AI findings triggering additional referral.

## DISCUSSION

In this study, we describe the development and implementation of a longitudinal, competency-based screening echocardiography curriculum for CHRs in a rural American Indian community. With participants starting with no prior ultrasound experience and little formal general medical training, two progressed successfully to complete all program requirements in order to scan semi-autonomously. Collectively, these findings demonstrate the feasibility of developing community-based echocardiography capacity for structural heart screening in rural areas with limited cardiac specialty care using a structured educational framework. The majority of prior publications for echocardiography task-shifting education are designed for targeted screening for select cardiac pathologies, e.g., rheumatic heart disease and heart failure with reduced ejection fraction.^8,9,20^ Our broad diagnostic targets were based on prior screening efforts^6^ and thusly required a more comprehensive structural heart disease screening echocardiography protocol. In turn, our educational structure needed to align with the complexity of the protocol, even though vast majority of image interpretation was not a required competency for the learners, outside acute cardiac emergency findings.^33^

Notably, the curriculum extended beyond image acquisition. During design, we identified that a sustainable screening echocardiography program would require a broad set of professional competencies in addition to psychomotor skills including patient communication, navigation of digital workflows, image storage and sharing, hardware maintenance, triage of AI-generated reports, recognition of potentially serious findings, and management of appropriate primary care and subspecialty referral pathways. Community-engaged research conducted within this Tribal community has consistently highlighted the importance of trust, cultural relevance, patient-centered care, and local ownership of health initiatives.^34,35^ Based on the outcomes of this research, training CHRs to manage the full screening encounter rather than simply acquiring images seemed to be particularly important for successful implementation in Tribal settings. In promotion of the professional nature of the CHR sonographer position, the competencies are serving as a framework for on-going programmatic quality assurance efforts and skill maintenance. Identifying the unique skillset needed seems particularly important when training community-based workforces since the CHR sonographer tasks differ substantially from traditional sonography or medical trainees.

As predicted, we encountered substantial heterogeneity in learner progression and engagement during the curriculum. Learners entered training with varied educational backgrounds, limited prior exposure to online learning, and differing levels of digital literacy. This variability supports the use of competency-based educational principles, in which progression is determined by demonstrated skill acquisition rather than completion of a predetermined number of training hours.^29^ The explicit pathway to certification, along with the mandate that uncertified learners scan only with live proctoring, promoted a culture of safety in the program and prevented learners from entering patient encounters for which they were not yet competent to handle. Our deliberate practice experience mirrors prior task-shifting publications’ imaging quality learning curves,^9,21^ with our learners needing 19-29 post-workshop scans to demonstrate a degree of readiness, i.e., submission of independently-obtained qualifying examinations. These findings support the importance of post-workshop proctored training phase with individualized assessments of imaging skills.

One of the most important findings from our experience was the distinction between acquisition of the psychomotor skills to obtain basic POCSE-AI views and the competence required to obtain diagnostic quality studies. Several learners seemed subjectively able to complete the protocol by workshop end, but none of their generated studies had imaging quality to meet qualifying examination criteria dictated by the proposed downstream clinical process (AI-mediated image analysis). Objective competency emerged in our learners only after repeated image acquisition through deliberate practice sessions. This experience emphasizes that short-course ultrasound education is not only inadequate for a complex SHD screening protocol, but also that subjective assessments in a controlled workshop environment may overestimate readiness for independent practice.

Learner feedback provides valuable insight for future curriculum refinement. Although online didactics enabled flexible learning and reduced geographic barriers, participants identified challenges related to internet access and familiarity with digital learning platforms. These findings mirror broader concerns regarding digital infrastructure in rural and underserved communities.^36,37^ Future iterations should consider dedicated technology onboarding, alternative methods of content delivery when internet access is limited, and additional learner support early in training. At the same time, participants consistently valued individualized coaching and hands-on scanning experiences, reinforcing the continued importance of expert mentorship even in technology-enabled training models.

## Considerations for Scaling

Our findings provide insight into factors that may influence broader dissemination of task-shifting based programs for screening echocardiography. First, scaling of echocardiographic screening programs requires an educational infrastructure supporting competency development and quality assurance, as systems for continuing professional development appear equally important. Second, AI-assisted image quality assessment may provide a scalable mechanism for oversight, particularly in settings with limited expert feedback. In this curriculum, AI-derived measurements served not only as a clinical aid but also as an objective benchmark for qualifying examinations. Automated quality metrics using AI convolutional networks are showing promise in helping standardize assessment processes while reducing dependence on intensive expert review of every study.^38^ However, our learner feedback and experience suggest such tools should be viewed as augmentative rather than substitutive for expert human mentorship and tracking competencies granularly.

Leveraging existing CHRs as trusted members of their communities seems to represent a particularly promising scaling strategy and a more sustainable approach than relying exclusively on periodic outreach by external specialists. Community engagement, cultural relevance, local leadership, and responsiveness to community-identified priorities have emerged as recurring themes across multiple studies conducted within this Tribal partnership and rural communities.^34,39,40^ Future implementation efforts should therefore prioritize co-design with community stakeholders and evaluation of programmatic long-term outcome.

## Limitations

This study was conducted within a single Tribal community with a small number of participants, limiting generalizability. Longitudinal learner retention was challenging with a minority of the initial cohort of CHRs becoming certified. It is difficult to differentiate curriculum disengagement due to competing interests or due to inability to achieve interval required proficiency standards. Strategies to improve future engagement include early identification of participation barriers, targeted retention incentives, and opportunities for professional advancement. While the curriculum successfully trained some learners to reach independent scanning, further study is needed to evaluate long-term sustainability, maintenance of competency, and the impact of community-based screening programs on ultimate disease detection and clinical outcomes.

## CONCLUSION

In conclusion, a longitudinal, competency-based curriculum enabled CHRs without prior ultrasound experience to develop screening echocardiography skills to identify structural heart disease in a remote American Indian community. For underserved communities facing persistent barriers to specialty cardiac care, community-based echocardiography programs with community partnership, supported by AI and grounded in competency-based education may represent a promising and scalable strategy for improving access to structural heart disease screening.

## Data Availability

The data supporting the findings of this study are available from the corresponding author upon reasonable request, subject to applicable Tribal research approvals and participant confidentiality requirements.

## ACKNOWLEDGEMENTS

The authors thank the Tribal community health representatives who have dedicated their time and effort to make this work possible.

## SOURCES OF FUNDING

This work was supported by the American Heart Association as part of the AHA Rural PRO-CARE Network (award number 23HERNPRH1150359/Cincinnati Children’s Hospital Medical Center). https://doi.org/10.58275/AHA.23HERNPRH1150359.pc.gr.173736

## DISCLOSURES

The authors have no disclosures.

## Notes

### Competing Interest Statement

The authors have declared no competing interest.

### Clinical Trial

This study was not registered in a clinical trial registry because it was designed as a prospective evaluation of an educational curriculum.

### Author Declarations

This study was approved by the Cincinnati Children's Hospital and Medical Center and Phoenix Area Indian Health Service Institutional Review Boards and the participating Tribal Council.

